# From Awareness to Mitigation: A Needs Assessment of Cross-Cultural Competency and Implicit Bias Education Across Medical Training

**DOI:** 10.64898/2026.12.15.26370602

**Authors:** Anvitha Gogineni, Lily Kaufman, Tasha Posid

## Abstract

**Background:** Implicit biases – or unconscious stereotypes – are typically formed on the basis of identity (e.g., gender, sexual orientation, race/ethnicity) and have the potential to influence behavior and judgment when interacting with people across contexts. In the context of a physician-patient relationship, implicit biases held by both physicians and patients may impact communication, decision-making, and medical treatment/outcomes, perpetuating healthcare disparities. Although some curricula and education around implicit bias have been developed, formal research and prospective interventions are limited, particularly at the medical trainee level.

**Objective:** This study sought to identify what types of implicit bias education and training medical trainees have received to date and to explore what type and how much additional training about implicit biases trainees need to succeed in their positions and careers, via a formal needs assessment.

**Methods:** A prospective, cross-sectional survey was distributed to pre-medical undergraduate students, medical students, and residents/fellows at a single academic institution. The survey assessed perceived cross-cultural competence skills, attitudes toward providing care to diverse populations, satisfaction with current training, and preferences for future implicit bias mitigation curricula.

**Results:** A total of 216 participants responded (41 undergraduates, 109 medical students, 66 residents/fellows). All groups rated cross-cultural competence as important but reported moderate satisfaction with current training and did not feel adequately prepared to manage implicit biases. No trainees indicated satisfaction with their ability to deal with implicit biases held by patients or other healthcare team members. Regression modeling revealed that age, language background, imposter syndrome, marital status, and previous bias training were significant predictors of perceived skills and satisfaction. Trainees preferred shorter training formats (a single 2–3 hour session or weekly 1-hour sessions), and a majority expressed interest in participating in an Implicit Association Test.

**Conclusions:** Medical trainees across all levels of training indicated an interest in and need for cross-cultural and implicit bias mitigation training. These findings support the development and implementation of a standardized implicit bias curriculum beginning at the earliest stages of medical education.

## Introduction

As patient populations become increasingly diverse, physicians must be prepared to provide effective care across a broad range of cultural backgrounds and lived experiences. The Institute of Medicine has identified cross-cultural and diversity-focused education as an important strategy for enhancing healthcare quality and addressing persistent racial and ethnic disparities in care (1). Cross-cultural and implicit bias education has increasingly been incorporated into health professions education; however, evidence regarding the effectiveness of these curricula, particularly their ability to produce sustained behavioral change or improvements in patient care, remains limited (2–4). The fundamental justification for implicit bias curricula for physicians-in-training is to address inequities within the patient populations they serve and improve care through greater awareness of bias, enhanced provider-patient communication, cultural sensitivity, and a clearer understanding of patient-perceived barriers to seeking and accessing healthcare (4,5). Given evidence that implicit racial and ethnic biases are present among healthcare professionals and trainees and may influence clinical interactions and patient outcomes, training programs should provide learners with opportunities to recognize potential biases and develop strategies to mitigate their influence on patient care (5,6).

Implicit biases are defined as thoughts and feelings that are automatically activated and exist outside of conscious awareness, making implicit biases difficult to acknowledge and control (7). Implicit biases can be related to race or ethnicity, age, gender, nationality, sexual orientation, and/or a variety of other social identities (8–10). Healthcare professionals, like everyone else, can hold and exhibit these implicit biases (5). The existence of implicit bias among other healthcare professionals and medical trainees, including medical students, is an emerging area of study and some limited work has been done to attempt to educate medical trainees about implicit biases, with some focus on the effect of these biases on clinical decision making (i.e. patient care and patient outcomes) (11–13).

In the scholarly literature, implicit biases are measured via an Implicit Association Test (IAT) (14), which has been widely used in both education and cognitive psychology, with emerging implications for medical education and healthcare training. Limited work examining these biases, including training to mitigate these biases, has been studied at the trainee level (11–13). In one study, pre-clinical medical students reflected on the ways in which implicit biases can affect patient care and medical decision-making at both an individual and institutional level (11). While early education focused simply on making medical trainees aware of the existence of biases, more recent education and curricula have shifted towards management of these existing biases (12), although methods have been varied and disparate. For example, the use of role-playing and active learning exercises within an implicit bias curriculum for medical students resulted in increased self-reported and observed knowledge, comfort, and skill in addressing bias (13). Other studies have identified the need for opportunities for medical students to recognize and confront their own implicit biases, but less standardized work has been conducted prospectively to identify and address implicit biases that medical trainees may face when working with diverse patient populations (15,16).

In the current study, we sought to inform the development of effective cross-cultural and implicit bias education for medical trainees. Although implicit bias mitigation training represents one potential strategy for addressing disparities associated with physician and institutional bias (17), curricula should be responsive to learners’ prior experiences, perceived needs, and stage of training. Building on existing implicit bias mitigation initiatives, including training implemented for faculty and staff involved in medical school admissions (18), we conducted a survey-based needs assessment among undergraduate students, medical students, residents, and fellows. The primary aim was to characterize participants’ previous exposure to implicit bias and cross-cultural training and identify perceived gaps and educational needs that could inform the development of future training curricula across the medical education continuum.

## Methods

### Participants

Participants were current pre-medical undergraduate students, medical students, residents, or fellows at our single institution. For the purposes of data analysis, residents and fellows were grouped into a single post-medical school category given the low number of fellows currently employed at our institution. Undergraduates were pre-medical students involved in pre-medical student organizations on campus (N=246 approached) emailed via a listserv known to investigators (n=41 participated, 16.7% response rate). All medical students in our institution’s College of Medicine (N=836 approached) were emailed via a group listserv available through the institution (n=109 participated, 13.0% response rate). Current residents and fellows were emailed individually as identified through their departmental websites (N∼740 approached; n=66 participated, 11.2% response rate).

### Materials and Procedure

The Institutional Review Board at our institution approved this prospective survey study (IRB #2022E0502). Because no existing standardized instrument adequately captured the domains of interest for this needs assessment, a study-specific pre-curriculum survey was developed by a PhD-trained education specialist with more than 10 years of experience in behavioral and social science survey design. The instrument was designed to assess learners’ prior experiences with and perceived needs related to cross-cultural and implicit bias education. The survey and written consent process were administered electronically via REDCap to learners across the medical education continuum at our institution, including undergraduate pre-medical students, medical students, residents, and fellows. Recruitment occurred from June 8^th^, 2022, to August 18^th^, 2022.

Participants were asked to self-assess their ability to deliver culturally competent care as it relates to patient biases, as well as confidence in providing this type of care. Participants were asked to provide basic demographic information (14 items: multiple choice and free response), perceptions of explicit cross-cultural skills (10 items: multiple choice), experiences with cultural competency and bias mitigation training (18 items: multiple choice), and preferences for an ideal implicit bias mitigation curriculum implementation (3 items: multiple choice and free response). Responses to questions were structured on a five-point Likert scale or in multiple-choice format, in conjunction with the use of a published and standardized cross-cultural care self-assessment for cultural competency (19). The survey was composed of 4 sections with a total of 44 questions and is summarized in Appendix A.

Study data were collected and managed using REDCap electronic data capture tools (20,21). REDCap (Research Electronic Data Capture) is a secure, web-based software platform designed to support data capture for research studies, providing 1) an intuitive interface for validated data capture; 2) audit trails for tracking data manipulation and export procedures; 3) automated export procedures for seamless data downloads to common statistical packages; and 4) procedures for data integration and interoperability with external sources. REDCap was used for survey creation, distribution, and data storage. Informed consent was obtained via REDCap prior to participants viewing the survey. The survey took approximately 10-15 minutes to complete.

Participants had the option of being entered into a raffle to win a gift card at the completion of the survey.

### Statistical Analysis

All data analysis was performed using SPSS Statistics software (IBM SPSS Statistics for Windows, version 27.0. Armonk, NY: IBM Corp). Data are presented as means (standard deviations) or proportions (percentages). Per study objectives, analyses were performed comparing group differences (e.g. undergraduates vs. medical students vs. residents/fellows) via chi-square tests for categorical variables, as well as t-tests (2 variables) and ANOVAs (3 or more variables) for continuous variables. Single-sample t-tests were used to compare single group means to a pre-determined standard (e.g., neutral). Linear (continuous) or logistic (categorical) regression modeling was conducted to examine predictors of outcome variables of interest.

As a secondary analysis and to further explore whether learner background influenced perceptions beyond educational progression alone, secondary analyses were performed using separate 2 × 3 factorial ANOVAs for each continuous outcome. First-generation status (yes/no) and current training level (undergraduate, medical student, resident/fellow) were included as fixed between-subjects factors to evaluate their independent and interactive associations with study outcomes. Statistical significance was set at *p* < 0.05.

## Results

### Study Sample

Demographics across each cohort and for the total sample appear in Table 1. Broadly, there were slightly more female than male participants; participants had a mean age of 25.6 years (SD=4.22, Range=18-36), the majority were single/unmarried (69.4%), Caucasian (60.6%), non-Hispanic or Latino (92.1%), spoke English as a first language (60.6%), were born in the United States (90.7%), and were not first-generation college students (81.0%).

**Table 1.**
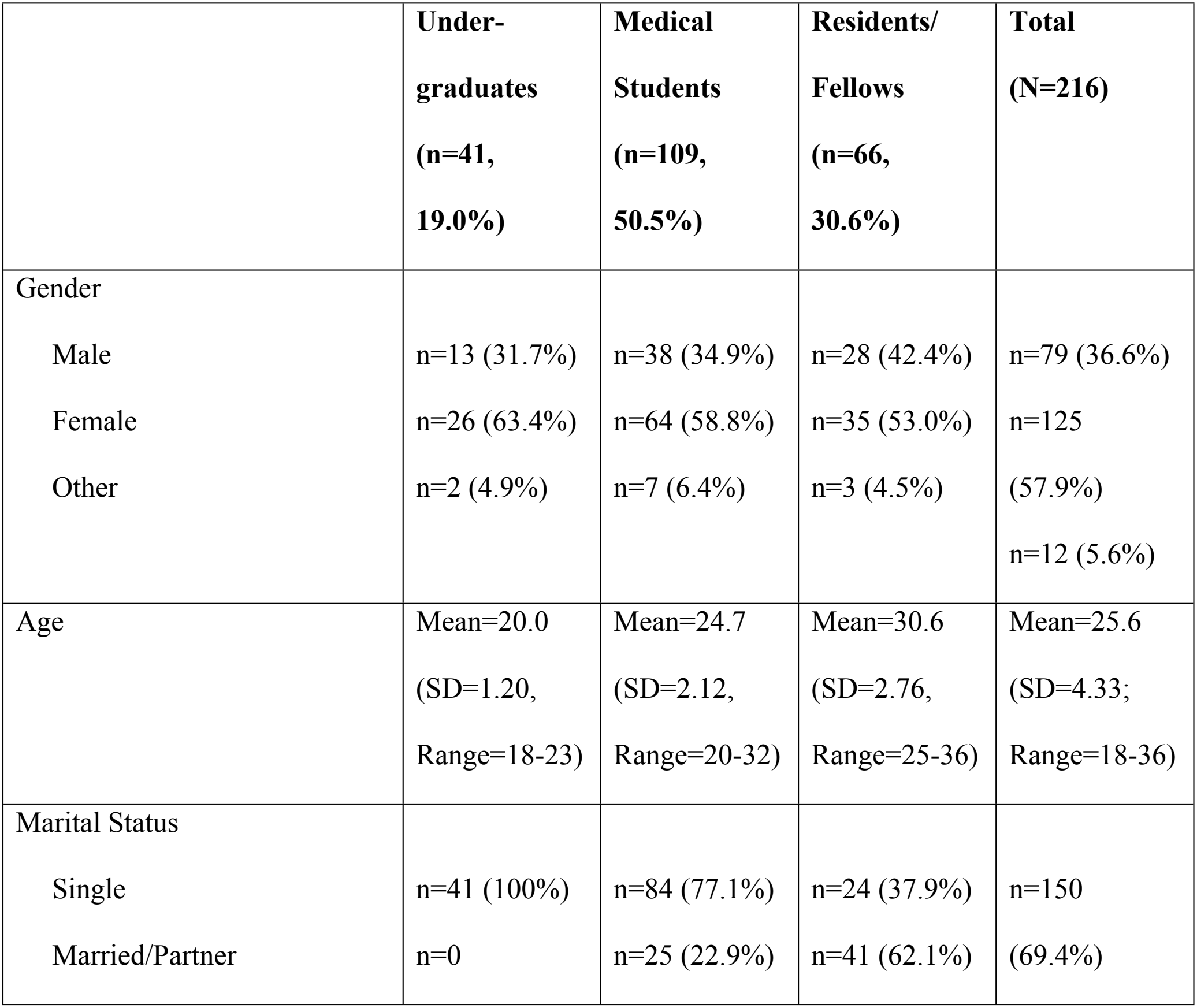
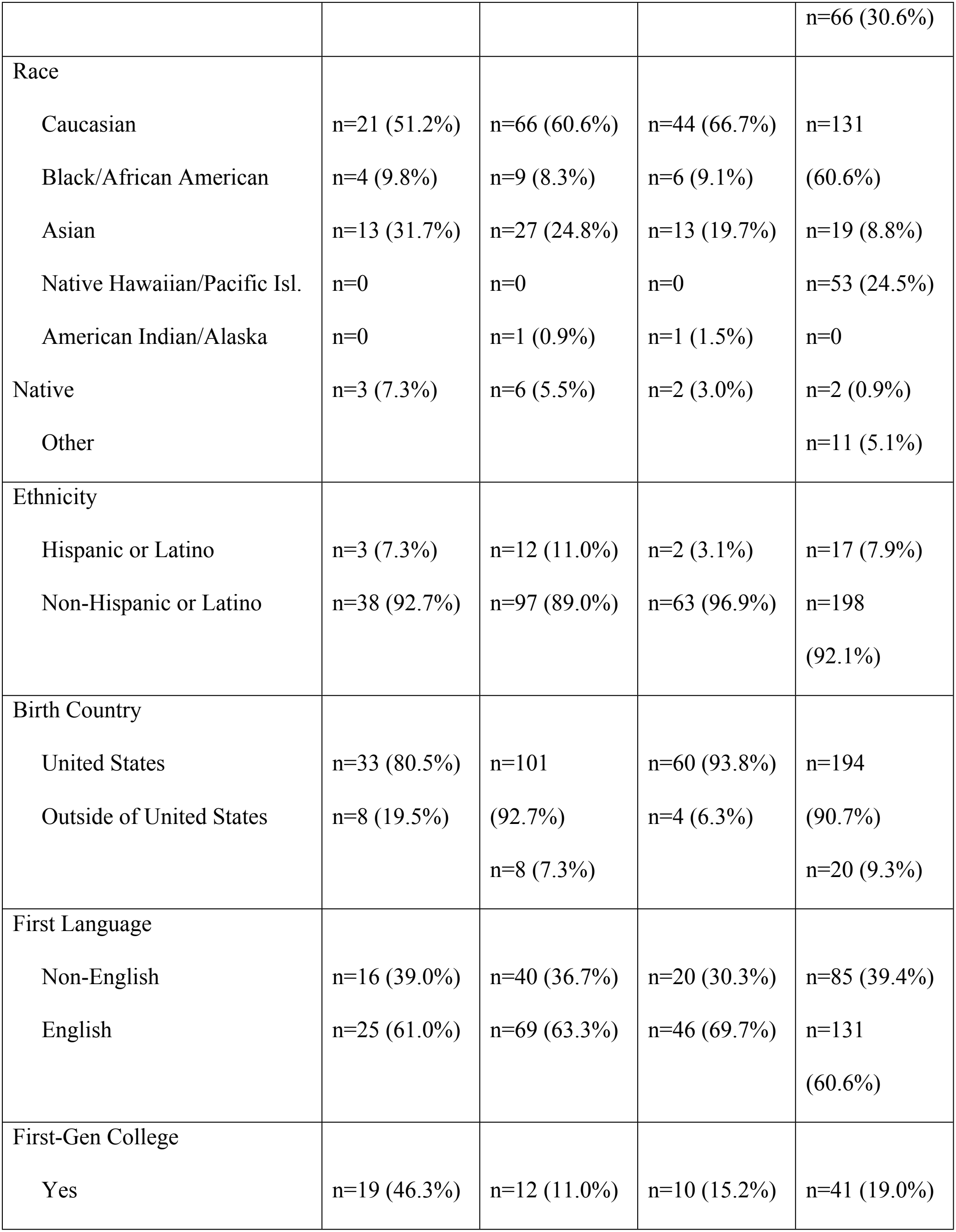
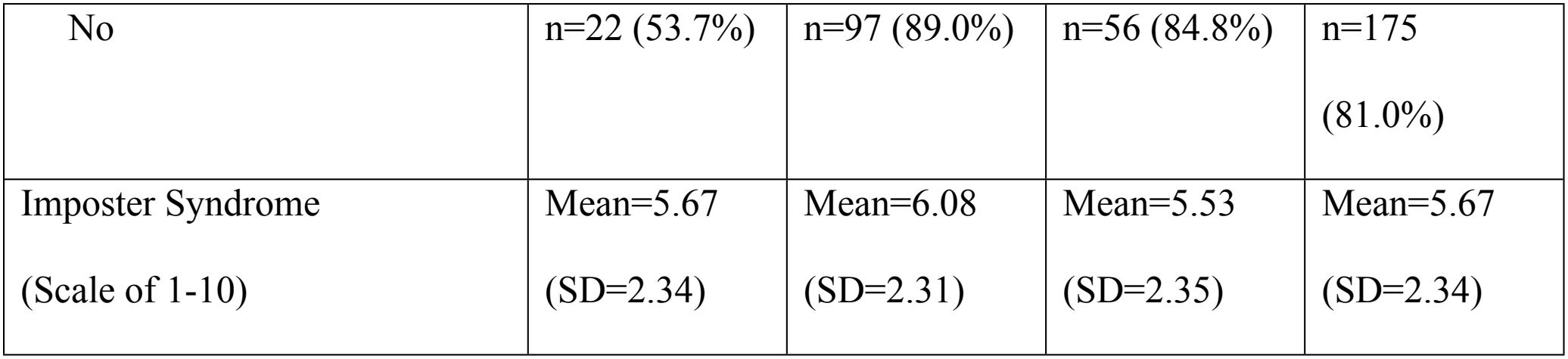
Demographics and descriptive information for the study sample.

### Perceived Skillfulness in Delivering Cross-Cultural Care

Learners were first asked to rate their perceived skillfulness when interacting with people from diverse backgrounds (see Figure 1). Broadly, learners rated themselves as more skillful than not in terms of cross-cultural competence, with all groups exceeding ‘neutral’ (ps<0.05) but significantly distant from ‘ceiling’ level (ps<0.001). Interestingly, undergraduate pre-medical students rated themselves non-significantly higher (Mean (M)=4.2/5) compared to either medical students (M=3.8/5) or residents/fellows (M=3.6/5; p=0.241). Only when asked if they felt skillful interacting with racial and ethnic minorities (as compared to the other items in this section) did trainees indicate competence.

**Figure 1.**
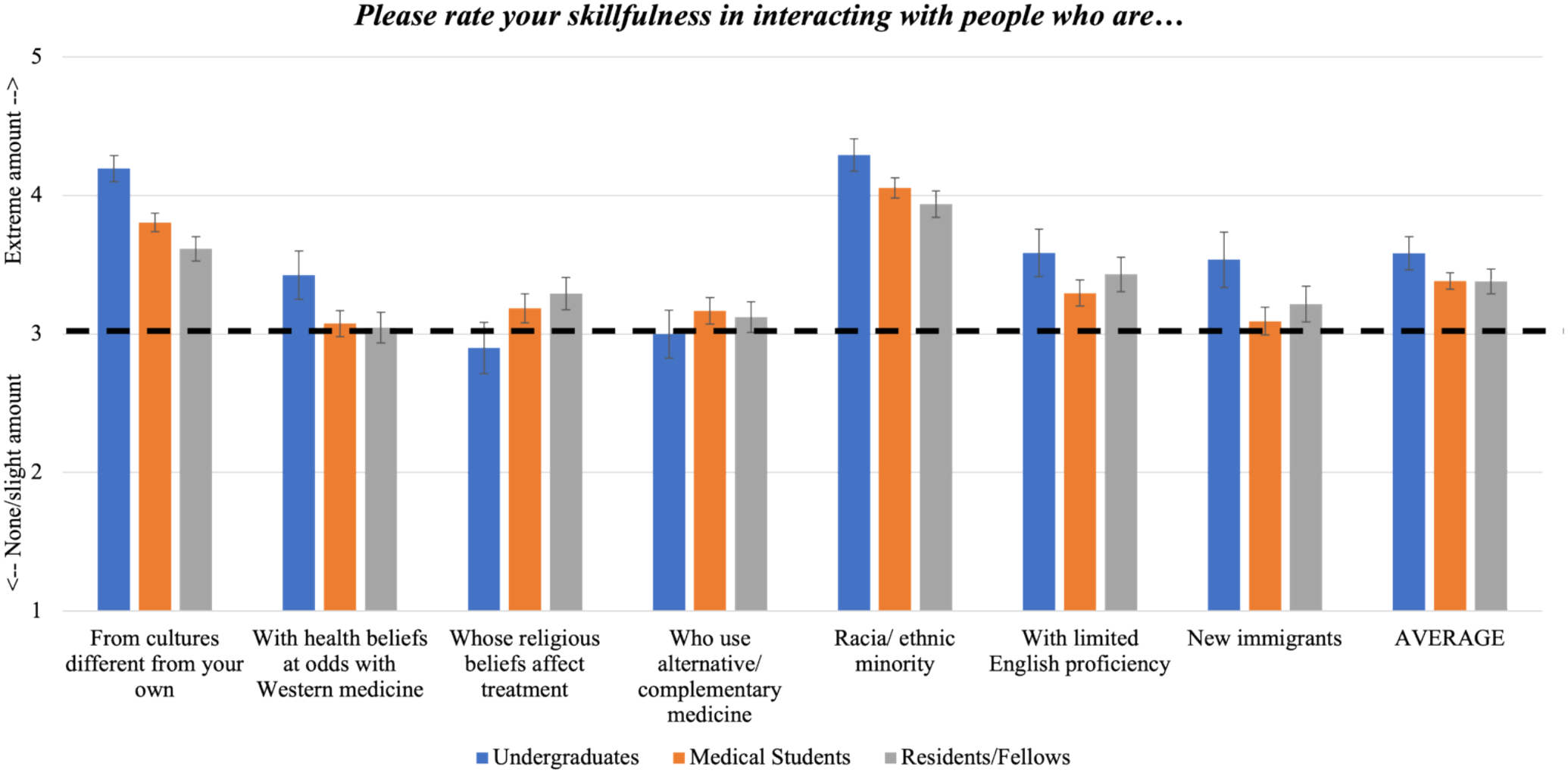
Learners’ perceived skillfulness when interacting with people from diverse backgrounds.

Regression modeling was conducted on the aggregate perceived skillfulness across the items in this section of questions, with the following variables entered as predictors: level of training (undergraduate, medical student, resident/fellow), year in training, age, gender, marital status, race, ethnicity, birth country (United States vs. Other), English (English as first-language vs. not), first-generation status, self-rating of imposter syndrome (scale of 1-10), and whether they had previously participated in an implicit bias training session (Table 2). Modeling indicated that age, language, and imposter syndrome predicted greater perceived skill in cross-cultural competence and communication: With older participants (p=0.023), non-English (as a first language) speakers (p=0.001), and those who felt less imposter syndrome (p=0.021) reporting higher skills.

**Table 2.** Logistic and Linear Regression Modeling. Bold represents significant predictors at p<0.05.

|  | Current CCC Skills (Avg) | Importance (Avg) | Satisfaction (Avg) | Want to participate in training |
|---|---|---|---|---|
| Education | p=0.090 | p=0.315 | p=0.837 | p=0.746 |
| Year | p=0.411 | p=0.536 | p=0.065 | p=0.670 |
| Age | **p=0.023** | p=0.453 | p=0.507 | p=0.571 |
| Gender | p=0.940 | **p=0.026** | p=0.164 | p=0.160 |
| Marital status | p=0.055 | p=0.246 | **p=0.027** | p=0.866 |
| Race | p=0.839 | p=0.359 | p=0.788 | p=0.867 |
| Ethnicity | p=0.690 | p=0.417 | p=0.099 | p=0.265 |
| Birth Country | p=0.965 | p=0.256 | p=0.204 | p=0.905 |
| Language | **p=0.001** | p=0.797 | p=0.221 | p=0.818 |
| First-Gen Status | p=0.002 | p=0.674 | p=0.145 | p=0.705 |
| Imposter Syndrome | **p=0.021** | p=0.219 | p=0.136 | p=0.519 |
| Previous Bias Training | p=0.206 | p=0.571 | **p<0.001** | **p=0.011** |
| MODEL | p<0.001 | p=0.274 | p<0.001 | p=0.408 |

|  | **Yes** | **Not Sure** | **No** |
|---|---|---|---|
| Undergrads | n=6 (14.6%) | N=6 (14.6%) | n=29 (70.7%) |
| Med Students | n=56 (51.4%) | n=37 (33.9%) | n=16 (14.7%) |
| Residents | n=42 (63.6%) | n=16 (24.2%) | n=8 (12.1%) |

### Perceived Importance of Delivering Cross-Cultural Care

Learners were next asked how important they felt it was to provide clinical care to diverse patient populations (see Figure 2). All participants, regardless of level of training, indicated this was extremely important (all ps>0.001 vs. ‘neutral’). Of all groups, medical students (M=4.5/5) indicated slightly higher rates compared to residents (M=4.2/5) and undergraduate students (M=4.2/5).

**Figure 2.**
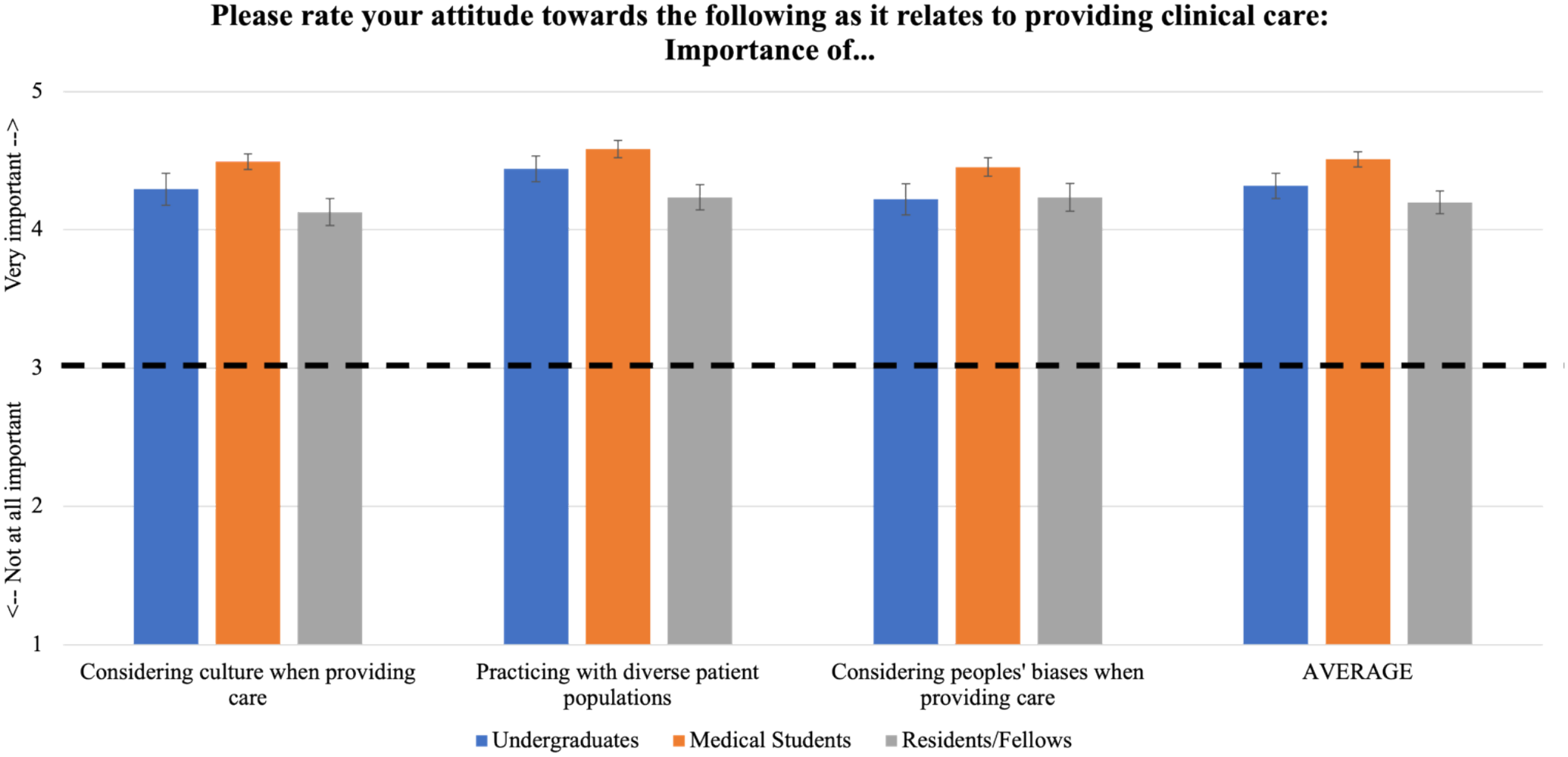
Learners’ attitudes towards providing clinical care to diverse patient populations.

Regression modeling was conducted on the aggregate index of perceived importance in practicing cross-cultural care across the items in this section and included the same predictors as previously mentioned (Table 2). Modeling indicated that gender (p=0.026) was a significant predictor, with females (M=4.4/5) reporting higher perceived importance compared to males (M=4.3/5).

### Satisfaction with Training to Deliver Cross-Cultural Care

Given that trainees thought it was important to deliver competent cross-cultural care, we also asked them to indicate their level of satisfaction both with their current level of training and with the amount of training still needed to succeed both in their current program and in their future careers (see Figure 3). Regardless of training level, learners indicated they were satisfied with their current cross-cultural communication abilities (ps<0.001 vs. ‘neutral’), with their current level of education on implicit biases (ps<0.001 vs. ‘neutral’), and with their current ability to mitigate their own biases (ps<0.001 vs. ‘neutral’). Of note, these scores did not reach ceiling level (ps<0.001), indicating room for improvement.

**Figure 3.**
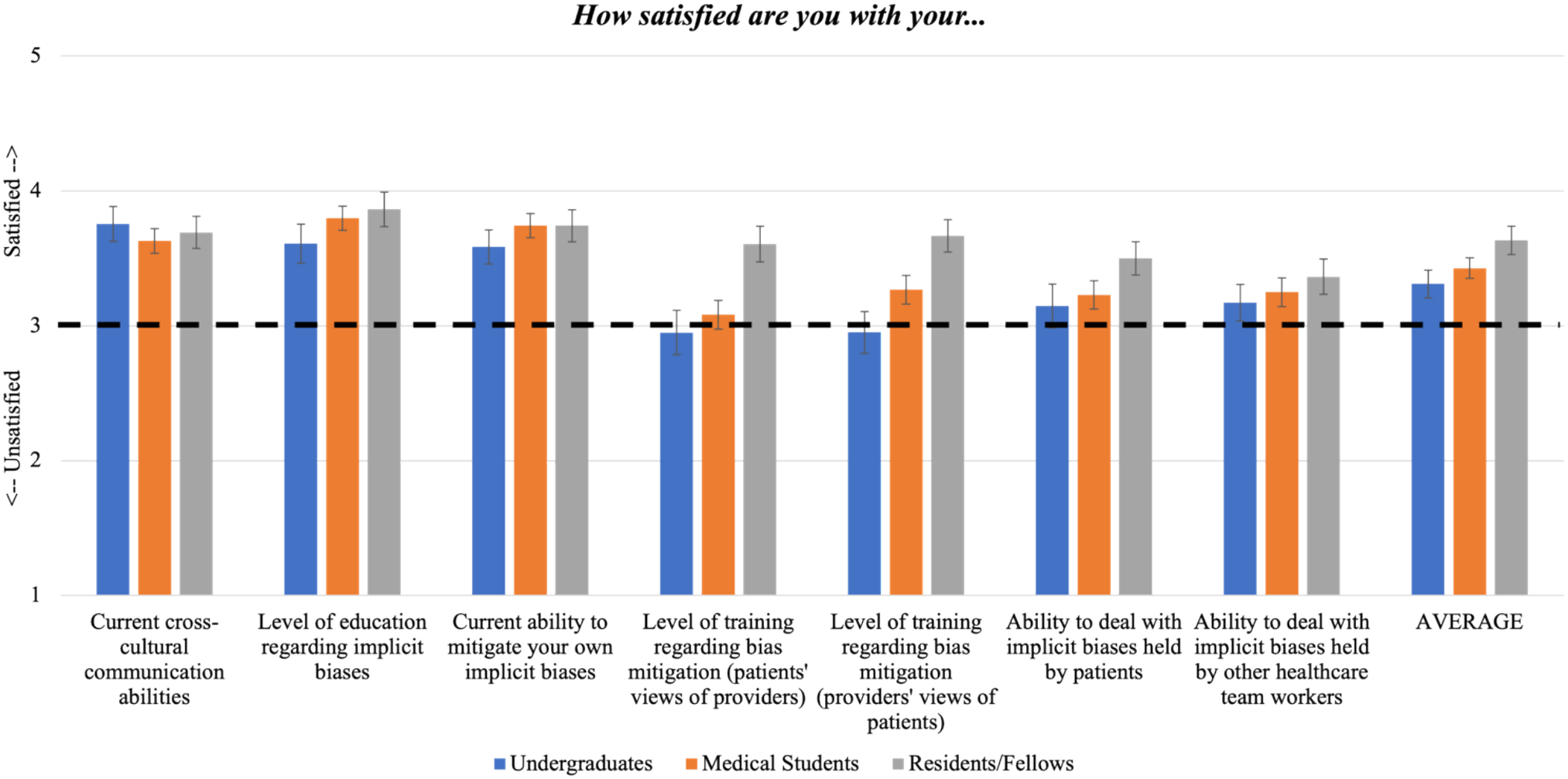
Learners’ satisfaction with their current level of cultural competency and implicit bias mitigation training.

When asked about training regarding bias mitigation by patients or providers, only residents and fellows indicated feeling satisfied (M=4.2/5, p=0.002; other training levels: p>0.05), again leaving for significant room for improvement. No trainees indicated satisfaction with their ability to deal with implicit biases held by patients or by other healthcare team workers (ps>0.1).

Regression modeling was conducted on the aggregate index of satisfaction with current level of training and education for cross-cultural competence and implicit bias mitigation (Table 2).

Marital status and previous bias training were significant predictors in this model, with those who indicated they were single (p=0.027) and those who had previously participated in some type of implicit bias mitigation training (p<0.001) indicating higher satisfaction.

As seen in Figure 4, learners were also asked how much cross-cultural communication training and implicit bias mitigation training are needed for success in their current and future positions in the healthcare field. Residents/fellows (M=4.0/5) thought they needed more cross-cultural training, as compared to medical students (M=3.6/5) and undergraduates (M=3.5/5, p=0.019), with all three groups indicating more training was broadly needed (ps<0.05).

**Figure 4.**
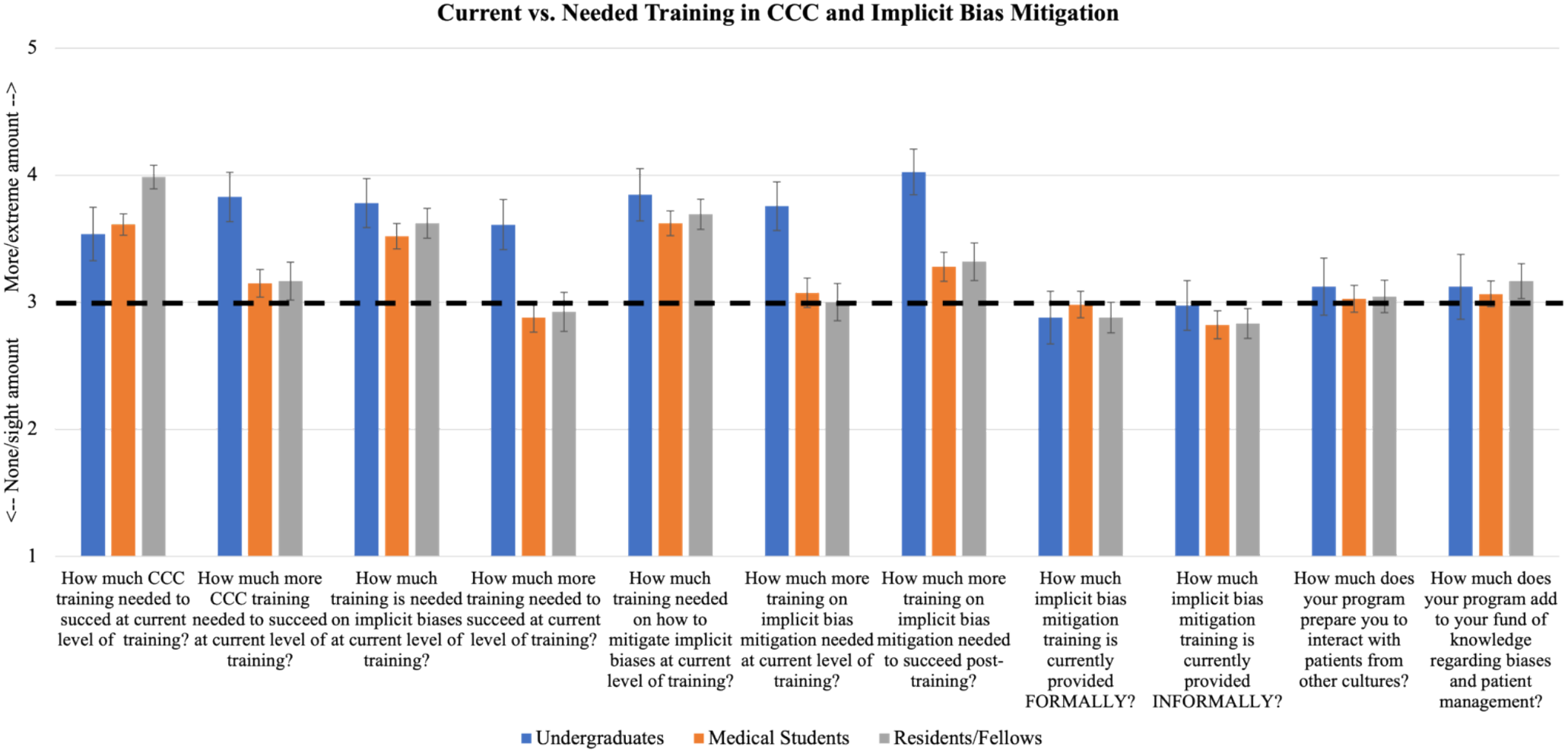
Learners’ current vs. needed implicit bias mitigation and CCC training. “CCC” denotes “cross-cultural communication”

Undergraduates also indicated that significantly more of this training was needed at their current level (M=3.8/5, p=0.005). All three groups similarly felt implicit bias training was needed at their current level of training (p=0.393), and undergraduates again reported wanting more than they currently receive both currently (M=3.6/5, p=0.004) and in future training (M=3.8/5, p=0.003). When asked how much implicit bias training had been provided currently, all three training groups agreed (ps>0.7) that they did not receive enough implicit bias mitigation training; scores did not significantly differ from neutral for formal training (ps>0.1), informal training (ps>0.1), or fund of knowledge (ps>0.1).

Secondary factorial ANOVAs examined the effects of first-generation status, training level, and their interaction on each outcome (Table 4). First-generation status was significantly associated with perceived cross-cultural skillset and imposter syndrome, whereas training level was significantly associated with perceived importance of cross-cultural skills. A significant interaction between first-generation status and training level was observed for satisfaction with cross-cultural skills, indicating that the relationship between first-generation status and satisfaction differed across stages of training. Estimated marginal means, interaction plots, and corresponding p-values for all analyses are presented in Table 4.

**Table 4.**
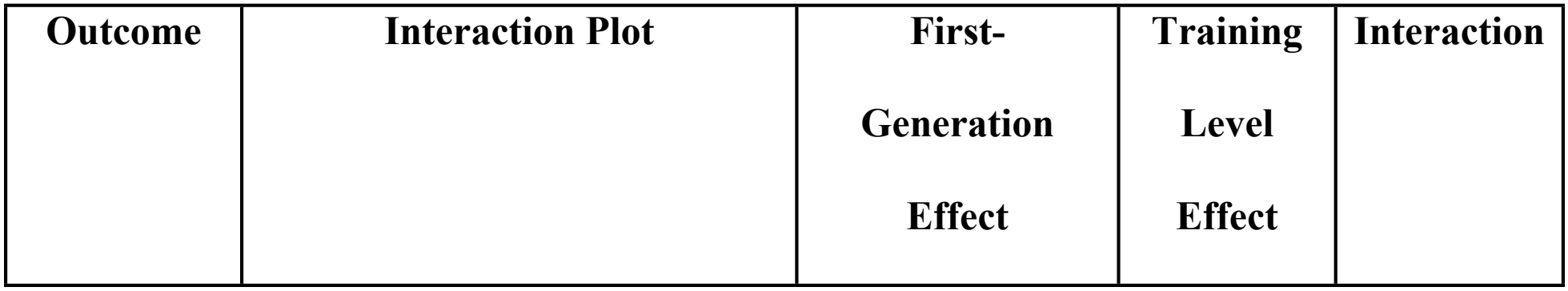
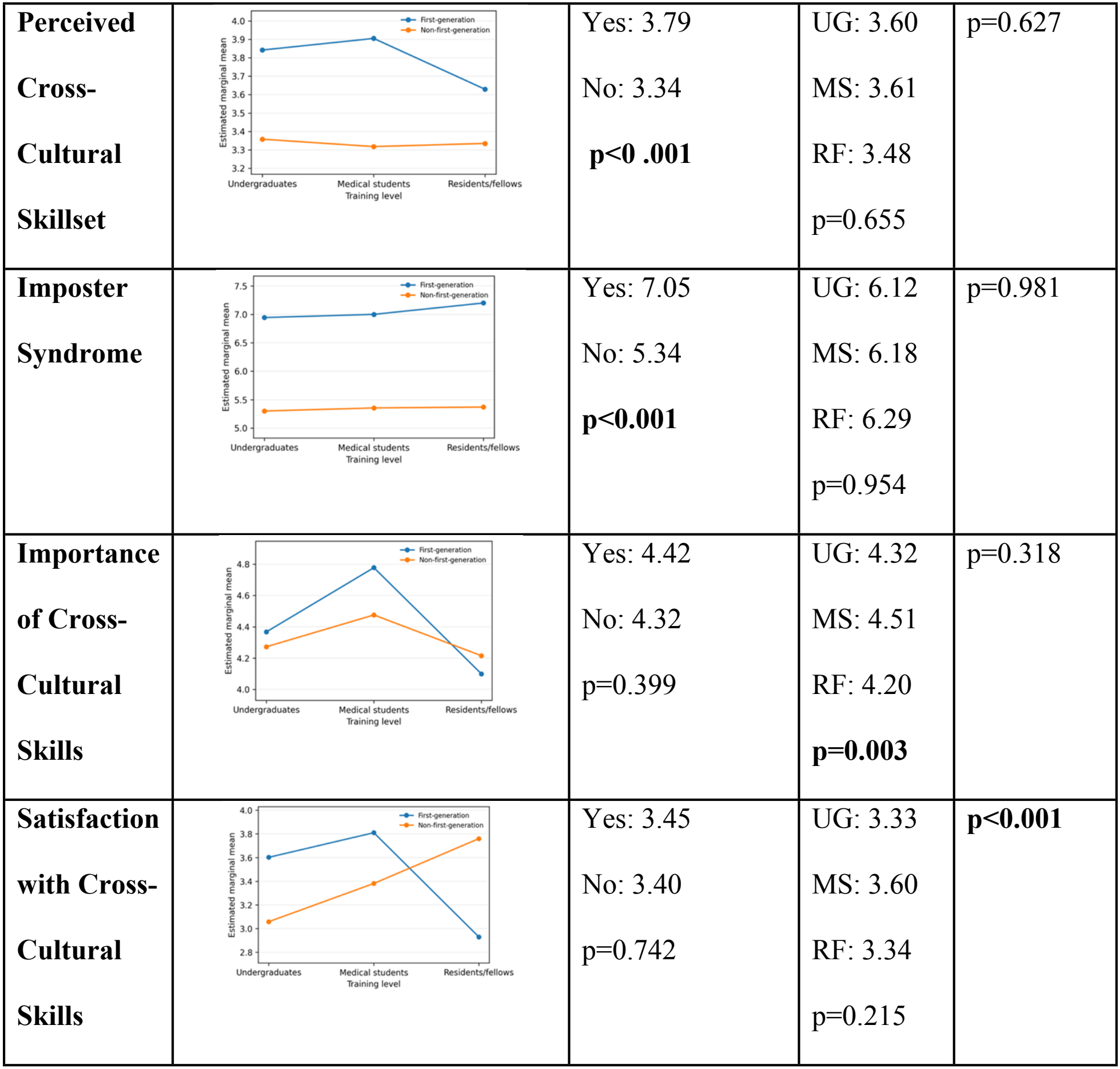
Factorial ANOVA results examining first-generation status and training level across learner-reported outcomes.

### Learner Preferences for Cross-Cultural Competency Curriculum Design

We next asked learners for whom they thought a cross-cultural communication curriculum would be most relevant (see Figure 5). Interestingly, learners thought this type of training would be useful across the academic spectrum, from undergraduates to senior faculty. The most popular demographic was clinical med students (84%), interns (81%), and pre-clinical medical students (80%), followed closely by junior (74%) and senior residents (68%), as well as junior (75%) and senior (77%) faculty.

**Figure 5.**
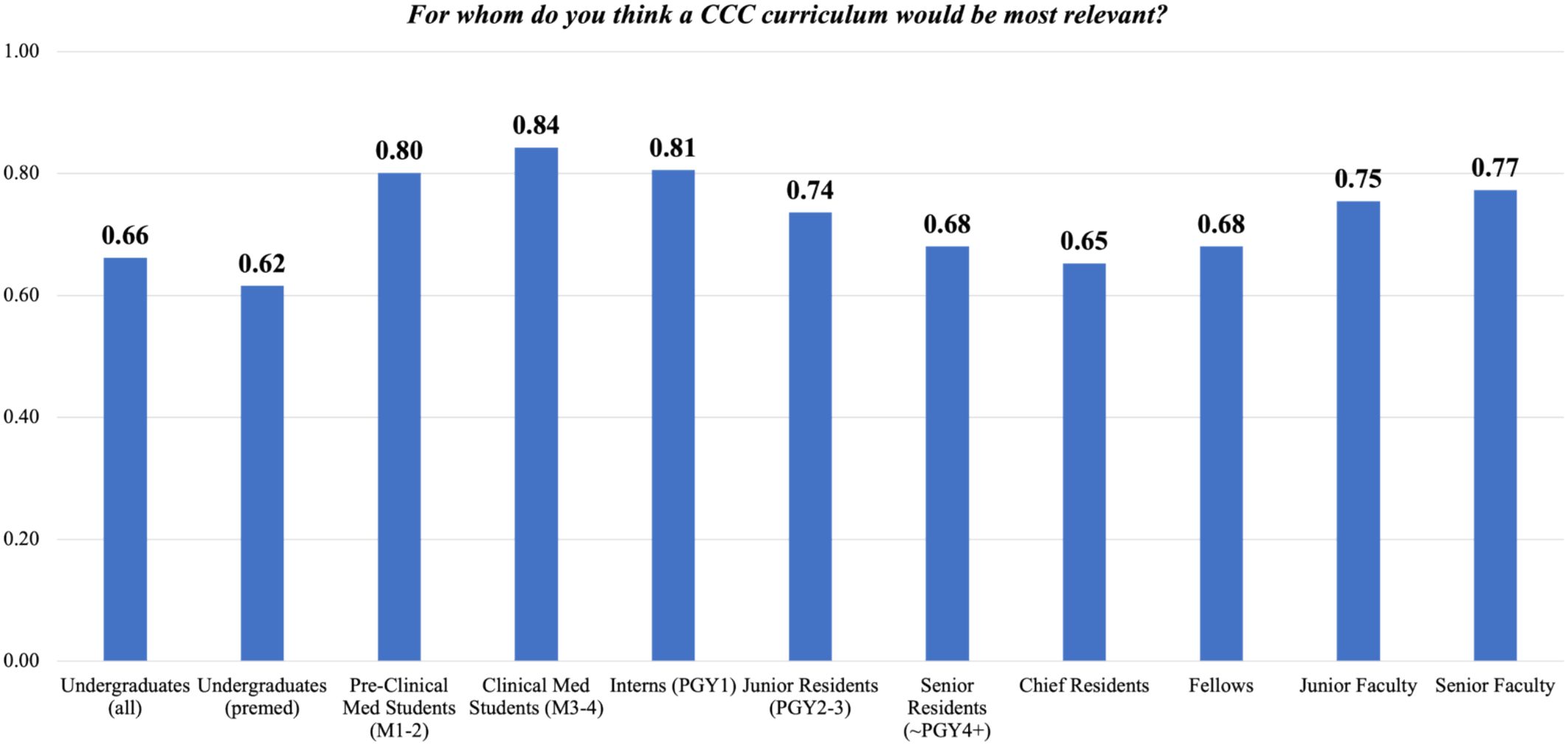
Learners’ perceptions of who would benefit most from a CCC curriculum. “CCC” denotes “cross-cultural communication”

Participants were also asked to select a format preference for this type of training (see Figure 6). In a forced-choice response, learners indicated their preference as a single 2-3 hour session (31%) or a 1-hour weekly session (30%). Fewer respondents indicated a minority preference for a 2-3 day course/selective (16%), asynchronous didactics (13%), or a full-day single session (6%).

**Figure 6.**
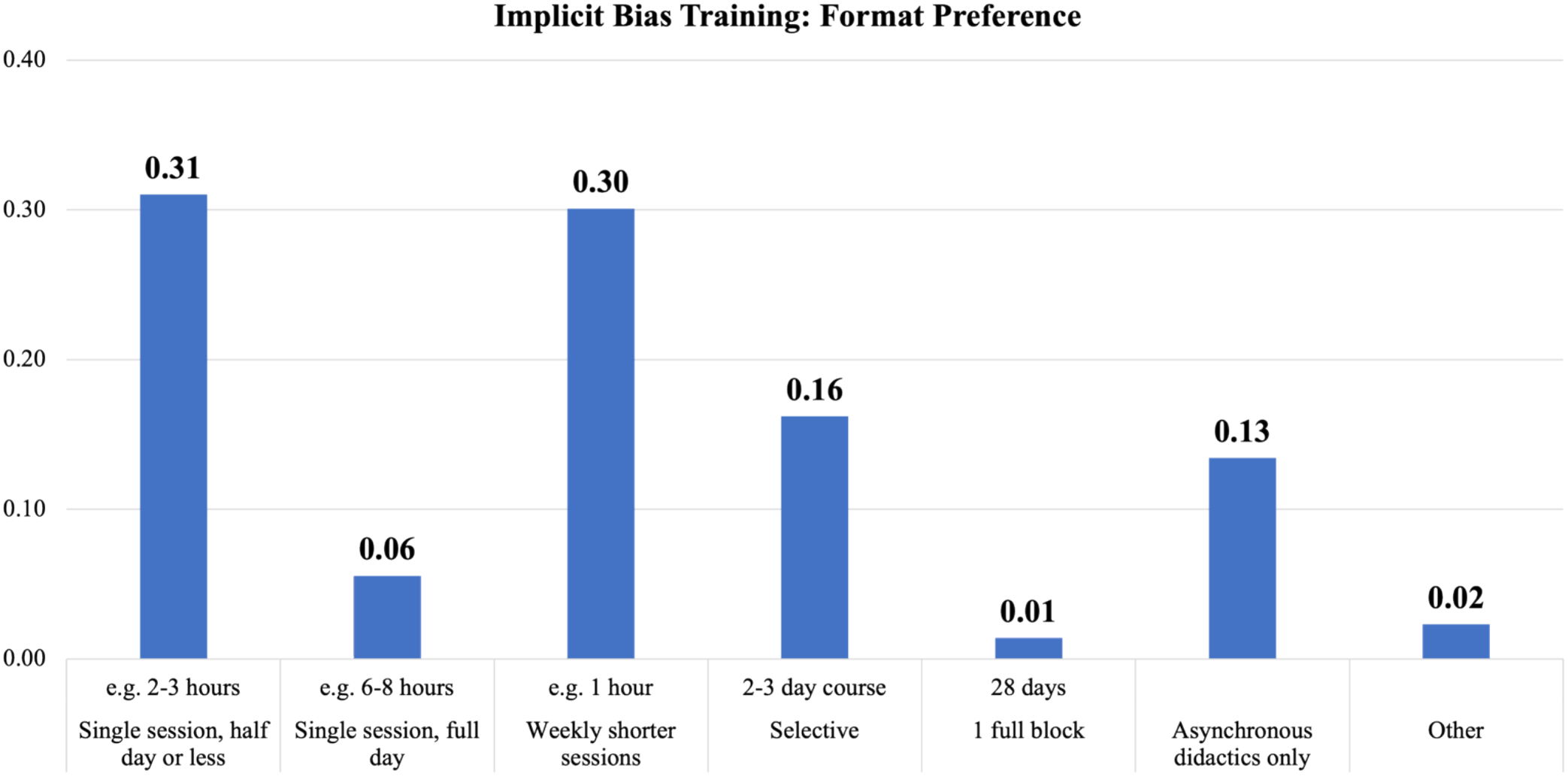
Learners’ preferences of format for implicit bias mitigation training

Open-ended responses describing participants’ prior implicit bias training were reviewed descriptively to characterize the settings and formats in which previous training occurred (i.e., categories of prior training described in the open-ended responses). Participants who reported prior implicit bias training described considerable variability in both the setting and format of their previous educational experiences. Training occurred across undergraduate, medical school, residency, and fellowship settings and included online or virtual training (29/91, 31.9%), lectures or didactic sessions (26/91, 28.6%), seminars or workshops (13/91, 14.3%), and small-group or discussion-based activities (5/91, 5.5%). Use of an Implicit Association Test (IAT) or other implicit bias self-assessment was also reported in 17/91 (18.7%) responses. Several participants described repeated exposure to implicit bias education across different stages of training; however, responses suggested that these experiences often emphasized awareness or recognition of implicit bias rather than strategies for mitigating its effects.

Given that our institution makes available a 90-minute implicit bias mitigation workshop to faculty and staff, we asked learners whether they would want to participate in this as well (see Figure 7). Learners did, with 51% of undergraduates and 39% of medical students and residents/fellows interested, with no statistical differences across training level (p>0.1).

**Figure 7.**
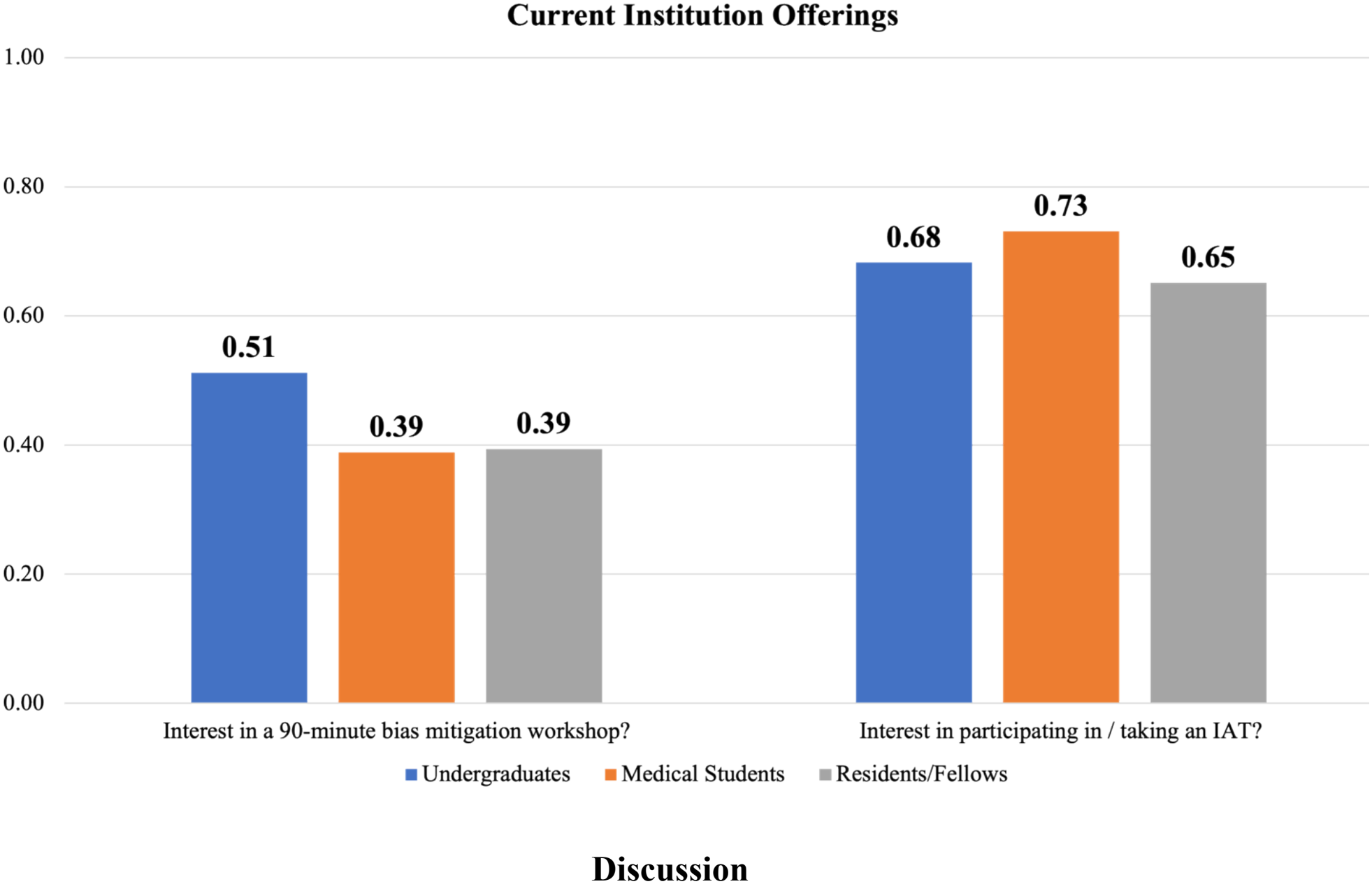
Learners’ interest in participating in a 90-minute implicit bias mitigation workshop and taking an IAT

Participants were even more interested in taking an IAT, with 68% of undergraduates, 73% of medical students, and 65% of residents/fellows expressing interest (p>0.1).

## Discussion

Implicit biases are unconscious attitudes or stereotypes associated with aspects of identity that may influence perceptions, judgments, and behaviors (7–10). Although such biases can affect individuals across settings, their presence among healthcare professionals is particularly consequential because of their potential influence on clinical decision-making, patient-provider communication, and disparities in care (5,17). Cross-cultural competency training provides a broader framework for preparing healthcare professionals to recognize and respond effectively to differences in patients’ backgrounds, experiences, and perspectives; within this framework, recognition and mitigation of implicit bias represent important components of equitable patient care. Accordingly, although the present needs assessment evaluated participants’ experiences with and perceptions of cross-cultural competency training broadly, we interpret these findings in the context of implicit bias mitigation as one important and actionable component of such training. Our findings demonstrate both a perceived need and strong learner interest in additional cross-cultural education, supporting the development of curricula that explicitly incorporate strategies for recognizing and mitigating implicit bias across the medical education continuum.

Medical trainees at earlier stages of medical training reported similar or worse levels of preparedness to overcome implicit biases compared to medical trainees at later stages of medical training. Overall, no learners across training levels felt prepared to deal with implicit biases.

Although expected to pick up cross-cultural and implicit bias mitigation skills and strategies informally through exposure and interactions with patients from a variety of backgrounds (i.e. ‘live’ or ‘on the fly’ during training), even our most advanced trainees, residents and fellows, did not feel prepared to deliver proper care accounting for these biases. This lack of preparedness felt by resident physicians and fellows with multiple years of clinical experience demonstrates that exposure itself is not sufficient to adequately neutralize implicit biases. This finding is consistent with evidence from Vela et al. (2022), who found that while awareness-raising interventions can engage providers in establishing egalitarian goals, these changes are not sustained and have not demonstrated behavior change in clinical or learning environments (22). This trend across training levels indicates a need for standardized and/or prospective implicit bias mitigation training at even the earliest stages of medical training. Institutions should strive to provide resources and education for the purpose of mitigating implicit bias to trainees at all levels, from undergraduate pre-med students to medical students, to residents and fellows.

Our secondary analysis further suggests that learners’ perceptions of cross-cultural competency are shaped not only by their stage of training, but also by the experiences they bring to medical education. First-generation learners reported greater perceived cross-cultural skills despite simultaneously reporting higher levels of imposter syndrome, a pattern that differed from the broader association between greater self-confidence and perceived cross-cultural competency observed in our sample. Although the mechanisms underlying this finding cannot be determined from the present study, first-generation learners may draw upon experiences navigating different social, cultural, or institutional environments that contribute to their perceived ability to understand and interact with individuals from backgrounds different from their own. This interpretation is consistent with emerging literature advocating for an asset-based approach to first-generation medical students and recognizing the unique perspectives and strengths that their lived experiences may contribute to learning and patient care (25). These findings reinforce the importance of approaching cross-cultural and implicit bias education as more than a standardized transfer of knowledge. Learners enter these curricula with different lived experiences, perspectives, and existing competencies that may themselves represent important educational assets.

At the same time, the higher levels of imposter syndrome observed among first-generation learners highlight the importance of considering the learning environment in which these curricula are delivered. Prior work suggests that learners’ backgrounds and identities may contribute to feelings of imposterism and diminished belonging within medical education, while feelings of acceptance, safety, and being valued are central to learners’ sense of belonging (26,27). Accordingly, curricula that ask learners to engage in potentially sensitive discussions of identity, culture, bias, and inequity should foster an environment in which learners can contribute their perspectives without increasing feelings of uncertainty or exclusion. The observed interaction between first-generation status and training level further supports the potential importance of learner background when designing such curricula, although this finding warrants cautious interpretation given the distribution of first-generation participants across training levels in our sample.

An additional finding was the relationship between imposter syndrome and perceived cross-cultural competence, with lower imposter syndrome predicting greater self-reported cross-cultural skills. Given the high prevalence of imposter syndrome among medical trainees (23,24), this finding suggests that learners’ perceptions of their cross-cultural abilities may be influenced, at least in part, by broader perceptions of their own competence. Importantly, as mentioned previously, first-generation learners departed from this overall pattern: despite reporting higher levels of imposter syndrome, they also reported greater perceived cross-cultural skills. This interpretation is consistent with emerging literature advocating for an asset-based approach to first-generation medical students and recognizing the unique perspectives and strengths that their lived experiences may contribute to learning and patient care (28).

Together, these findings reinforce the importance of approaching cross-cultural and implicit bias education as more than a standardized transfer of knowledge. Learners enter these curricula with different lived experiences, perspectives, existing competencies, and levels of confidence that may influence how they perceive and engage with this training. At the same time, the higher levels of imposter syndrome observed among first-generation learners highlight the importance of the learning environment in which these curricula are delivered. Prior work suggests that learners’ backgrounds and identities may contribute to feelings of imposterism and diminished belonging within medical education (29,30). Recent multi-institutional data from surgical trainees further demonstrate that imposter syndrome is associated with potentially modifiable features of the training environment: a greater sense of belonging and fewer experiences of microaggressions were associated with less severe imposter syndrome (31). These findings shift some of the focus from the individual learner to the educational environment itself and suggest that curricula addressing identity, culture, bias, and inequity should create opportunities for learners to contribute their perspectives while fostering belonging and engagement. The observed interaction between first-generation status and training level further supports the potential importance of learner background when designing such curricula, although this finding warrants cautious interpretation given the distribution of first-generation participants across training levels in our sample.

For medical educators, these findings highlight that identifying a need for cross-cultural and implicit bias training is only the first step; how that training is designed and delivered is equally important. Existing interventions vary considerably in quality and effectiveness, with some producing little benefit or even unintended effects, underscoring the limitations of one-time or ad hoc awareness-based approaches (3,32). Evidence-based frameworks instead emphasize creating a supportive learning environment, developing knowledge of how bias influences behavior and patient care, promoting self-awareness, and providing learners with actionable strategies to recognize and mitigate bias (2,16). Educators must also balance these principles with learner preferences and curricular feasibility. Although participants in our study favored relatively brief training formats, shorter interventions may be effective for increasing awareness and knowledge, whereas more intensive or longitudinal approaches may be necessary to develop and sustain skills in bias recognition and management (16,33). Thus, rather than viewing implicit bias education as a discrete training requirement, educators should consider developmentally appropriate approaches that combine feasible initial instruction with opportunities for continued reflection, application, and skill development over time.

This study contained some limitations. First, this was a single-institution study; therefore, the findings may not be generalizable across all training institutions. This limitation is somewhat mitigated by the diversity within the institution, given that these trainees likely trained at institutions outside of the study’s institution. Second, a low response rate can detract from generalizability. However, survey studies involving medical trainees typically yield low response rates. Our slightly higher response rate for residents and fellows aligns with national trends (34). Additionally, low response rates are typically seen at large, public institutions, in cases where incentives are not offered, and when recruitment is conducted via a university listserv, all of which were true in the current study (35,36). Third, survey studies may contain selection bias, meaning that participants self-selected to take this survey. Fourth, this study relied on self-reported measures of cultural competence, which may not correlate with actual clinical behavior; the study did not employ the IAT. Fifth, social desirability bias may have led respondents to overestimate their skills or interest in training. Finally, the cross-sectional design limits causal inferences.

## Conclusion

Implicit biases are unconscious attitudes or stereotypes that may influence perceptions, judgments, and behaviors, including within clinical interactions. In healthcare, these biases may affect patient-provider communication, clinical decision-making, and ultimately contribute to disparities in care. Cross-cultural competency and implicit bias mitigation education therefore represent important components of preparing trainees to provide equitable care to increasingly diverse patient populations. However, despite growing attention to these topics, evidence regarding how best to design and implement effective training across the medical education continuum remains limited. In this study, we conducted a needs assessment across undergraduate pre-medical students, medical students, residents, and fellows to characterize prior exposure to cross-cultural and implicit bias education, perceived competency, and preferences for future training. Our findings demonstrate substantial learner interest in additional education while also highlighting important differences in perceived competency and training needs across learner backgrounds and stages of training. Collectively, these findings support the development of evidence-based, developmentally appropriate approaches to cross-cultural competency and implicit bias mitigation that recognize learners’ existing experiences and competencies while providing opportunities for continued reflection and skill development throughout medical training.

## Data Availability

All data is already provided as part of the submitted article.

## Acknowledgements

The authors would like to thank the Clinical Research Team members who assisted with this project, Aliza Khuhro and Dairon Denis-Diaz.

## References

1. Unequal Treatment: Confronting Racial and Ethnic Disparities in Health Care (with CD) [Internet]. Washington, D.C.: National Academies Press; 2003 [cited 2026 Aug 4]. Available from: https://www.nationalacademies.org/publications/12875 doi:10.17226/12875

2. Sukhera J, Watling C. A Framework for Integrating Implicit Bias Recognition Into Health Professions Education. Acad Med. 2018 Jan;93(1):35–40. doi:10.1097/ACM.0000000000001819

3. Hagiwara N, Duffy C, Cyrus J, Harika N, Watson GS, Green TL. The nature and validity of implicit bias training for health care providers and trainees: A systematic review. Sci Adv. 2024 Aug 16;10(33):eado5957. doi:10.1126/sciadv.ado5957

4. Gonzalez CM, Garba RJ, Liguori A, Marantz PR, McKee MD, Lypson ML. How to Make or Break Implicit Bias Instruction: Implications for Curriculum Development. Acad Med. 2018 Nov;93(11S):S74–81. doi:10.1097/ACM.0000000000002386

5. FitzGerald C, Hurst S. Implicit bias in healthcare professionals: a systematic review. BMC Med Ethics. 2017 Dec;18(1):19. doi:10.1186/s12910-017-0179-8

6. Gutman CK, Musto S, Bylund CL, Smith J, Plaza M, Thompson M, et al. Interventions to Mitigate Implicit Racial Bias in Graduate Medical Education Trainees: A Systematic Review. J Racial Ethn Health Disparities. 2026 Aug;13(4):3313–30. doi:10.1007/s40615-025-02501-x

7. Hall WJ, Chapman MV, Lee KM, Merino YM, Thomas TW, Payne BK, et al. Implicit Racial/Ethnic Bias Among Health Care Professionals and Its Influence on Health Care Outcomes: A Systematic Review. Am J Public Health. 2015 Dec;105(12):e60–76. doi:10.2105/AJPH.2015.302903

8. Maina IW, Belton TD, Ginzberg S, Singh A, Johnson TJ. A decade of studying implicit racial/ethnic bias in healthcare providers using the implicit association test. Soc Sci Med. 2018 Feb;199:219–29. doi:10.1016/j.socscimed.2017.05.009

9. Chapman EN, Kaatz A, Carnes M. Physicians and Implicit Bias: How Doctors May Unwittingly Perpetuate Health Care Disparities. J Gen Intern Med. 2013 Nov;28(11):1504–10. doi:10.1007/s11606-013-2441-1

10. Glas KE, Faloye A. Unconscious (Implicit) Bias. J Cardiothorac Vasc Anesth. 2021 Apr;35(4):991–2. doi:10.1053/j.jvca.2020.11.009

11. Motzkus C, Wells RJ, Wang X, Chimienti S, Plummer D, Sabin J, et al. Pre-clinical medical student reflections on implicit bias: Implications for learning and teaching. Miller AC, editor. PLOS ONE. 2019 Nov 15;14(11):e0225058. doi:10.1371/journal.pone.0225058

12. Gonzalez CM, Grochowalski JH, Garba RJ, Bonner S, Marantz PR. Validity evidence for a novel instrument assessing medical student attitudes toward instruction in implicit bias recognition and management. BMC Med Educ. 2021 Dec;21(1):205. doi:10.1186/s12909-021-02640-9

13. Gonzalez CM, Walker SA, Rodriguez N, Noah YS, Marantz PR. Implicit Bias Recognition and Management in Interpersonal Encounters and the Learning Environment: A Skills-Based Curriculum for Medical Students. MedEdPORTAL. 2021 Jul 13;11168. doi:10.15766/mep_2374-8265.11168

14. Greenwald AG, McGhee DE, Schwartz JLK. Measuring individual differences in implicit cognition: The implicit association test. J Pers Soc Psychol. 1998;74(6):1464–80. doi:10.1037/0022-3514.74.6.1464

15. Ruben M, Saks NS. Addressing Implicit Bias in First-Year Medical Students: a Longitudinal, Multidisciplinary Training Program. Med Sci Educ. 2020 Dec;30(4):1419–26. doi:10.1007/s40670-020-01047-3

16. Gonzalez CM, Walker SA, Rodriguez N, Karp E, Marantz PR. It Can Be Done! A Skills-Based Elective in Implicit Bias Recognition and Management for Preclinical Medical Students. Acad Med. 2020 Dec;95(12):S150–5. doi:10.1097/ACM.0000000000003697

17. Banerjee S, Aaysha Cader F, Gulati M, Capers Q. Racism and Cardiology: A Global Call to Action. CJC Open. 2021 Dec;3(12):S165–73. doi:10.1016/j.cjco.2021.09.014

18. Capers Q, McDougle L, Clinchot DM. Strategies for Achieving Diversity through Medical School Admissions. J Health Care Poor Underserved. 2018;29(1):9–18. doi:10.1353/hpu.2018.0002

19. Chun MBJ, Yamada AM, Huh J, Hew C, Tasaka S. Using the Cross-Cultural Care Survey to Assess Cultural Competency in Graduate Medical Education. J Grad Med Educ. 2010 Mar;2(1):96–101. doi:10.4300/JGME-D-09-00100.1

20. Harris PA, Taylor R, Thielke R, Payne J, Gonzalez N, Conde JG. Research electronic data capture (REDCap)—A metadata-driven methodology and workflow process for providing translational research informatics support. J Biomed Inform. 2009 Apr;42(2):377–81. doi:10.1016/j.jbi.2008.08.010

21. Harris PA, Taylor R, Minor BL, Elliott V, Fernandez M, O’Neal L, et al. The REDCap consortium: Building an international community of software platform partners. J Biomed Inform. 2019 Jul;95:103208. doi:10.1016/j.jbi.2019.103208

22. Vela MB, Erondu AI, Smith NA, Peek ME, Woodruff JN, Chin MH. Eliminating Explicit and Implicit Biases in Health Care: Evidence and Research Needs. Annu Rev Public Health. 2022 Apr 5;43(1):477–501. doi:10.1146/annurev-publhealth-052620-103528

23. Gottlieb M, Chung A, Battaglioli N, Sebok-Syer SS, Kalantari A. Impostor syndrome among physicians and physicians in training: A scoping review. Med Educ. 2020 Feb;54(2):116–24. doi:10.1111/medu.13956

24. Koenig L, Corbelli J, Rothenberger S, Merriam S. Multi-Institutional Assessment of Imposterism Among Internal Medicine Residents. J Gen Intern Med. 2026 May;41(6):1483–8. doi:10.1007/s11606-025-10156-x

25. Ansari DA, Waltrich N, Thabath I, Nguyen V, Challagondla V, Via ER, et al. The Power of First-Generation Medical Students: Mapping the Contours of Belonging in Medical School. Acad Med. 2025 Jul 4. doi:10.1097/ACM.0000000000006163

26. Kruskie ME, Frankel RM, Isaacson JH, Mehta N, Byram JN. Investigating feelings of imposterism in first-year medical student narratives. Med Educ. 2025 Mar;59(3):318–27. doi:10.1111/medu.15533

27. Sivananthajothy P, Adel A, Afhami S, Castrogiovanni N, Osei-Tutu K, Brown A. Equity, diversity, and…exclusion? A national mixed methods study of “belonging” in Canadian undergraduate medical education. Adv Health Sci Educ. 2024 May;29(2):611–39. doi:10.1007/s10459-023-10265-4

28. Boatright D, London M, Soriano AJ, Westervelt M, Sanchez S, Gonzalo JD, et al. Strategies and Best Practices to Improve Diversity, Equity, and Inclusion Among US Graduate Medical Education Programs. JAMA Netw Open. 2023 Feb 8;6(2):e2255110. doi:10.1001/jamanetworkopen.2022.55110

29. Henry TL, Rollin FG, Olakunle OE. How to Create a Diversity, Equity, and Inclusion Curriculum: More Than Checking a Box. Ann Fam Med. 2024 Mar;22(2):154–60. doi:10.1370/afm.3078

30. Benjamin IJ, Valentine CM, Oetgen WJ, Sheehan KA, Brindis RG, Roach WH, et al. 2020 American Heart Association and American College of Cardiology Consensus Conference on Professionalism and Ethics: A Consensus Conference Report. J Am Coll Cardiol. 2021 Jun;77(24):3079–133. doi:10.1016/j.jacc.2021.04.004

31. Brown RF, Posid T, Lund S, Cooper AB, L’Hullier JC, Sheppard OO, et al. Imposter Syndrome Across Surgical Subspecialties: Scratching the Surface [Internet]. In Review; 2024 [cited 2026 Dec 9]. Available from: https://www.researchsquare.com/article/rs-5257288/v1 doi:10.21203/rs.3.rs-5257288/v1

32. Cooper LA, Saha S, Van Ryn M. Mandated Implicit Bias Training for Health Professionals—A Step Toward Equity in Health Care. JAMA Health Forum. 2022 Aug 11;3(8):e223250. doi:10.1001/jamahealthforum.2022.3250

33. Gill AC, Zhou Y, Greely JT, Beasley AD, Purkiss J, Juneja M. Longitudinal outcomes one year following implicit bias training in medical students. Med Teach. 2022 Jul 3;44(7):744–51. doi:10.1080/0142159X.2021.2023120

34. Matthew Hughes JD, Azzi E, Rose GW, Ramnanan CJ, Khamisa K. A survey of senior medical students’ attitudes and awareness toward teaching and participation in a formal clinical teaching elective: a Canadian perspective. Med Educ Online. 2017 Jan;22(1):1270022. doi:10.1080/10872981.2016.1270022

35. Kellerman S. Physician response to surveys A review of the literature. Am J Prev Med. 2001 Jan;20(1):61–7. doi:10.1016/S0749-3797(00)00258-0

36. Saleh A, Bista K. Examining Factors Impacting Online Survey Response Rates in Educational Research: Perceptions of Graduate Students. J Multidiscip Eval. 2017 Sep 27;13(29):63–74. doi:10.56645/jmde.v13i29.487

